# Household Water Insecurity, Intimate Partner Violence, and Maternal and HIV Care Engagement in Rwanda: A Nationally Representative Cross-Sectional Analysis of the 2025 Demographic and Health Survey

**DOI:** 10.64898/2026.12.22.26371221

**Authors:** Veronique Whittaker

## Abstract

**Background:** Household water insecurity disproportionately burdens women in sub-Saharan Africa and may contribute to intimate partner violence (IPV) and barriers to healthcare access. However, these relationships remain understudied using recent nationally representative data. This study examined associations between household water insecurity, IPV, and maternal and HIV-related healthcare utilization among ever-partnered women in Rwanda.

**Methods:** We analyzed nationally representative, cross-sectional data from the 2025 Rwanda Demographic and Health Survey (RDHS). Of 14,283 women interviewed, 5,266 completed the domestic violence module, and 3,626 ever-partnered women had complete household water and covariate data. Household water insecurity was classified using drinking-water source type and round-trip collection time: water secure (neither deficit), moderately insecure (one deficit), or severely insecure (both an unimproved source and collection time exceeding 30 minutes). Survey-weighted logistic regression models adjusted for sociodemographic and geographic characteristics. Primary outcomes were any past-year IPV and past-year physical or sexual IPV. Secondary outcomes included individual IPV domains, controlling behaviors, lifetime IPV, missed HIV testing, inadequate antenatal care (ANC; fewer than four visits), and delivery at the respondent’s or another home.

**Results:** Overall, 41.5% (95% CI: 38.9%–44.1%) of women experienced household water insecurity, including 31.9% with moderate and 9.6% with severe insecurity. Water-insecure women had higher unadjusted prevalence of any past-year IPV (40.4% vs. 32.4%; p < 0.001), physical or sexual IPV (26.6% vs. 21.0%; p < 0.001), and missed HIV testing (63.5% vs. 58.8%; p = 0.014). These associations were generally attenuated after adjustment. Binary water insecurity was associated with lower adjusted odds of partner controlling behaviors (adjusted odds ratio [aOR] = 0.83, 95% CI: 0.70–0.98). Severe water insecurity was associated with higher adjusted odds of any past-year IPV (aOR = 1.38, 95% CI: 1.07–1.79) and lifetime IPV (aOR = 1.42, 95% CI: 1.07–1.88). In exploratory urban-stratified analyses, water insecurity was associated with higher adjusted odds of past-year physical or sexual IPV (aOR = 1.68, 95% CI: 1.11–2.55), any past-year IPV (aOR = 1.50, 95% CI: 1.03–2.19), and lifetime IPV (aOR = 1.82, 95% CI: 1.29–2.56). No significant adjusted associations were observed with missed HIV testing, inadequate ANC, or delivery at the respondent’s or another home.

**Conclusions:** Severe household water insecurity was associated with higher odds of IPV among ever-partnered women in Rwanda, while exploratory analyses suggested additional associations among urban women. These findings highlight the importance of gender-responsive water infrastructure and accessible IPV prevention and support services to address intersecting structural vulnerabilities.

## Introduction

Household water insecurity, characterized by inadequate, unreliable, or physically burdensome access to drinking water, affects millions of households across sub-Saharan Africa and disproportionately burdens women and girls, who frequently bear primary responsibility for domestic water collection [1,2]. Beyond its direct implications for infectious disease and nutrition, growing global health scholarship identifies household water insecurity as an important structural determinant of psychosocial distress, intra-household conflict, and disruptions to health and well-being [3–5]. When women must travel long distances or spend extended periods waiting to collect water, the resulting time poverty and household resource constraints may contribute to interpersonal conflict over domestic responsibilities, financial pressures, and competing demands on women’s time and labor. These conditions may increase women’s vulnerability to intimate partner violence (IPV) [4–7]. Household resource insecurity and IPV may also intersect to influence women’s engagement with essential health services, including maternal healthcare and HIV testing [8–11]. Women experiencing physical, sexual, or emotional IPV, as well as coercive or controlling partner behaviors, may face restrictions on mobility, diminished decision-making autonomy, fear of disclosure, and limited control over household resources. These circumstances can impede timely antenatal care (ANC), facility-based childbirth, and routine HIV testing [8–10]. Conversely, accessible primary healthcare and community-based maternal health services may help sustain healthcare utilization despite household-level socioeconomic and environmental constraints [12].

Rwanda provides an important national context in which to examine these intersecting vulnerabilities. Over recent decades, the country has made substantial progress in maternal and reproductive health, including improvements in maternal mortality and high coverage of facility-based childbirth. These gains have been supported by investments in primary healthcare, community health worker networks, and community-based health insurance through Mutuelle de Santé [12,13]. Nevertheless, Rwanda’s steep topography, seasonal variability in rainfall, and patterns of urban and peri-urban growth contribute to geographic differences in access to improved drinking water sources and the time required for water collection. At the same time, intimate partner violence remains an important public health concern, with nationally representative survey data documenting persistent inequalities in women’s experiences of violence [13,14, 15].

Despite increasing recognition of the relationship between water insecurity and gender-based violence, evidence examining these intersecting risks using recent nationally representative data from Rwanda remains limited. In particular, it is unclear whether the severity of household water insecurity is associated with recent IPV and whether these associations extend to women’s engagement with maternal and HIV-related health services.

Using data from the 2025 Rwanda Demographic and Health Survey (RDHS), we examined three research objectives:

1. to estimate the prevalence and geographic and sociodemographic distribution of household water insecurity among ever-partnered women aged 15–49 years;
2. to assess crude and multivariable-adjusted associations between binary and severity-graded household water insecurity and IPV, including physical, sexual, and emotional violence and partner controlling behaviors; and
3. to evaluate associations between household water insecurity and engagement with HIV testing, ANC, and facility-based childbirth.

By examining both binary and severity-graded exposure measures, this study aims to clarify whether more severe household water deficits are associated with distinct patterns of gender-based violence and healthcare utilization.

## Materials and methods

### Study Design and Data Source

We conducted a secondary analysis of nationally representative, cross-sectional data from the 2025 Rwanda Demographic and Health Survey (RDHS), implemented by the National Institute of Statistics of Rwanda (NISR) in collaboration with the Ministry of Health (MOH) and the Demographic and Health Surveys (DHS) Program. Fieldwork was conducted between June 5 and October 25, 2025 [13].

The 2025 RDHS employed a two-stage, stratified cluster sampling design covering all five provinces of Rwanda (Kigali City, Southern, Western, Northern, and Eastern provinces) and urban and rural residential strata. The survey interviewed 14,283 women aged 15–49 years from 14,427 interviewed households.

The women’s domestic violence module was administered in the 50% subsample of households not selected for the men’s survey. Within eligible households, one woman was randomly selected for the domestic violence interview, following DHS privacy and respondent-safety procedures. A total of 5,266 women were selected and interviewed for this module [13].

For analyses of intimate partner violence, we restricted the sample to ever-partnered women, defined as women who were currently married or living with a partner (n = 3,120) or formerly married or living with a partner, including widowed, divorced, or separated women (n = 509). This yielded 3,629 ever-partnered respondents. After excluding three observations with missing household water collection time, the final complete-case analytical sample comprised 3,626 women.

Outcome-specific denominators reflected eligibility and item completeness. The analytical sample included 3,626 women for IPV and partner controlling-behavior outcomes, 3,585 for past-year HIV testing (excluding 41 women with missing or unknown testing recency), and 1,571 women with a live birth during the five years preceding the survey. Among the latter, 1,570 had non-missing ANC visit counts and 1,563 had valid delivery-location responses.

Reporting followed the Strengthening the Reporting of Observational Studies in Epidemiology (STROBE) guidelines (S2 Checklist) [15].

### Exposure Assessment: Household Water Insecurity

Household drinking-water characteristics were obtained from the household recode file (RWHR91FL.DTA) and linked to individual women’s records (RWIR91FL.DTA) using cluster identifiers (v001/hv001) and household identifiers (v002/hv002).

Household water insecurity was operationalized using two indicators: drinking-water source type and round-trip water collection time. Following the WHO/UNICEF Joint Monitoring Programme (JMP) service-level framework, basic drinking-water service requires an improved source and a collection time of no more than 30 minutes per round trip, including queuing. Collection times exceeding 30 minutes from an improved source constitute limited service [16].

The binary household water insecurity variable was coded as 1 if a household relied on an unimproved drinking-water source or required more than 30 minutes for round-trip water collection, and 0 otherwise. Water collection time was obtained from the household questionnaire variable hv204. Households with water on premises were assigned a collection time of zero minutes. Responses indicating unknown collection time were excluded.

For the primary exposure classification, unimproved sources were defined as unprotected wells, unprotected springs, surface water, and tanker-truck or cart-delivered water with a small tank. Improved sources included piped water into the dwelling or yard/plot, public taps or standpipes, boreholes or tube wells, protected wells, protected springs, rainwater, and bottled water.

To assess exposure severity, we constructed an operational three-category classification:

1. **Water secure:** Improved drinking-water source and collection time of 30 minutes or less.
2. **Moderately water insecure:** One water-access deficit, defined as either an unimproved source with collection time of 30 minutes or less or an improved source requiring more than 30 minutes for round-trip collection.
3. **Severely water insecure:** Both an unimproved drinking-water source and a round-trip collection time exceeding 30 minutes.

Water-secure households served as the reference category in severity-graded regression models. This classification was developed for the present analysis and should not be interpreted as an established WHO/UNICEF household water insecurity scale.

## Outcome Definitions

### Intimate Partner Violence and Partner Controlling Behaviors

The 2025 RDHS domestic violence module assessed experiences of violence perpetrated by a current or most recent husband or intimate partner using standardized DHS-8 domestic violence module items [13].

The primary IPV outcomes captured experiences during the 12 months preceding the interview. For individual violence items, responses indicating that an act occurred often or sometimes during this period were classified as positive.

Any past-year IPV and past-year physical or sexual IPV were specified *a priori* as primary study endpoints; domain-specific past-year IPV, partner controlling behaviors, lifetime IPV, and healthcare-utilization indicators were examined as secondary endpoints.

The following binary outcomes were constructed:

- **Any past-year IPV:** At least one reported act of physical, sexual, or emotional violence by a current or most recent intimate partner during the preceding 12 months.
- **Past-year physical or sexual IPV:** At least one act of physical or sexual violence during the preceding 12 months. This composite was aligned with the physical or sexual partner-violence domains of Sustainable Development Goal indicator 5.2.1.
- **Past-year physical IPV:** At least one reported act of physical violence during the preceding 12 months, including pushing, shaking, throwing an object, slapping, twisting an arm, pulling hair, punching, kicking, dragging, strangulation, burning, or threats or attacks involving a weapon.
- **Past-year sexual IPV:** At least one reported act of forced sexual intercourse, other unwanted sexual acts, or being forced to perform unwanted sexual acts during the preceding 12 months.
- **Past-year emotional IPV:** At least one reported act of humiliation, threats of harm, or insults or other behavior intended to make the respondent feel bad during the preceding 12 months.
- **Past-year partner controlling behaviors:** At least one reported controlling behavior by a current or most recent partner during the preceding 12 months. Behaviors included jealousy when the respondent spoke with other men, accusations of unfaithfulness, restrictions on meeting female friends, restrictions on contact with family, or insistence on knowing the respondent’s whereabouts. Responses indicating that a behavior occurred often or sometimes were classified as positive.

Lifetime IPV was examined as a secondary outcome and defined as any reported experience of physical, sexual, or emotional violence by a current or most recent partner at any point in the relationship (d104 and d106–d108).

### HIV and Maternal Healthcare Engagement

Three binary healthcare-utilization outcomes were examined.

#### Missed HIV testing during the preceding 12 months

Women were classified as not having undergone HIV testing during the preceding 12 months if they had never been tested (v781 = 0) or if their most recent HIV test occurred more than 12 months before the interview (v826a > 12). Analyses were restricted to women with valid HIV-testing recency information (n = 3,585).

#### Inadequate antenatal care

Inadequate ANC was defined as fewer than four antenatal visits during the most recent pregnancy resulting in a live birth (m14_1 < 4; n = 1,570). Although the WHO now recommends a minimum of eight antenatal contacts, the four-visit threshold was retained to provide a historically established and reproducible DHS coverage indicator.

#### Home or other-home delivery

Delivery outside a health facility was defined as childbirth occurring at the respondent’s home or another home (m15_1 = 11 or 12), rather than at a public or private health facility (n = 1,563).

## Covariates

All multivariable models adjusted for respondent age group, educational attainment, marital status, parity, household asset score, place of residence, and province.

Age was categorized as 15–24, 25–34, and 35–49 years, with 15–24 years as the reference category. Educational attainment was categorized as no formal education, primary education, and secondary or higher education, with no formal education as the reference category. Marital status was categorized as currently married or living with a partner versus formerly married or living with a partner, with current union status as the reference category. Parity was categorized as 0, 1–2, and 3 or more live births, with nulliparity as the reference category.

Place of residence was categorized as urban or rural, with urban residence as the reference category. Province was categorized as Kigali, South, West, North, and East, with Kigali as the reference category.

To minimize potential mathematical coupling between household drinking-water access and socioeconomic adjustment, we did not use the standard DHS wealth index in the primary models. Instead, we constructed a non-water household asset score using two binary indicators: household electricity access (hv206) and improved flooring material (hv213). The resulting score ranged from 0 to 2 and was categorized as low (0 assets), middle (1 asset), or high (2 assets).

Improved flooring (hv213 codes ≥ 21 and < 96) encompassed rudimentary wood planks or bamboo/palm and finished parquet/polished wood, vinyl or asphalt strips, ceramic tiles, cement, or carpet, contrasted against unimproved natural earth, sand, or dung floors (hv213 codes 11–12).

### Statistical Analysis

All analyses incorporated the complex RDHS sampling design. Survey weights, primary sampling units (v021), and sampling strata (v023) were incorporated into the analysis using the R survey package. Because the analytical sample was drawn from the domestic violence module subsample, the official domestic violence sampling weight (d005) was used for descriptive and regression analyses and divided by 1,000,000 according to DHS conventions.

Weighted descriptive statistics were calculated for sociodemographic characteristics and study outcomes. Differences in distributions and outcome prevalence by household water insecurity status were evaluated using design-adjusted Rao–Scott chi-square tests.

Survey-weighted logistic regression models were fitted using the svyglm function with a quasibinomial family and logit link. Crude odds ratios (ORs) and adjusted odds ratios (aORs), together with 95% confidence intervals (CIs), were estimated. The survey-design specification accounted for clustering, stratification, and unequal selection probabilities, while the quasibinomial specification allowed estimation of a dispersion parameter.

Two primary exposure specifications were evaluated. First, binary household water insecurity was modeled against water-secure households. Second, the three-category severity classification was modeled using water-secure households as the reference group. Multivariable models adjusted for age group, educational attainment, marital status, parity, non-water household asset score, urban or rural residence, and province.

Potential multicollinearity was assessed using generalized variance inflation factors (GVIF), with the adjusted GVIF statistic calculated as GVIF raised to the power of 1/(2 × degrees of freedom). Values were no greater than 1.30 across primary models, except for the sparse home-delivery model, which had an adjusted GVIF of 3.26. The latter model was interpreted cautiously because of sparse outcome events and potential model instability.

We conducted sensitivity and exploratory subgroup analyses to evaluate the robustness and potential contextual variation of the primary associations:

1. **Alternative socioeconomic adjustment:** Primary models were re-estimated using the five-category DHS household wealth quintile (v190) instead of the non-water household asset score.
2. **Alternative drinking-water source classification:** Tanker-truck and cart-delivered water sources were reclassified as improved sources to assess sensitivity to alternative source-classification assumptions.
3. **Residential stratification:** Binary water-insecurity models were estimated separately among rural women (n = 2,416) and urban women (n = 1,210).

Subgroup analyses were considered exploratory. All statistical tests were two-sided, with a nominal significance threshold of α = 0.05. Analyses were conducted using R version 4.4 and 4.6.2.

### Ethical Considerations

The 2025 RDHS protocol, including its domestic violence module, received ethical approval from the Rwanda National Ethics Committee and the ICF Institutional Review Board. Written informed consent was obtained from participants, and domestic violence interviews followed established WHO ethical and safety recommendations [13,17]. Authorization to download and analyze the de-identified datasets (RWIR91FL.DTA and RWHR91FL.DTA) was granted by The DHS Program on November 1, 2026. Because all data were publicly available and fully anonymized prior to investigator access, this secondary analysis did not involve human subjects under UCSF Human Research Protection Program guidelines and was exempt from institutional review board review.

## Results

### Study Population and Sociodemographic Characteristics

The final analytical sample comprised 3,626 ever-partnered women aged 15–49 years with complete household water and covariate data. Of these, 2,127 (58.7% unweighted) lived in water-secure households and 1,499 (41.3% unweighted) lived in water-insecure households. After application of domestic violence sampling weights, the estimated prevalence of household water insecurity was 41.5% (95% CI: 38.9%–44.1%), comprising 31.9% with moderate insecurity and 9.6% with severe insecurity.

Sociodemographic characteristics differed significantly by household water insecurity status with respect to educational attainment, parity, non-water household assets, place of residence, and province (all p < 0.001). Women in water-insecure households were more likely to have primary education (70.8% vs. 57.5%), have three or more live births (59.1% vs. 51.4%), and have a low non-water household asset score (50.9% vs. 27.9%). They were also substantially more likely to reside in rural areas (85.3% vs. 59.9%). The distribution of age group and marital status did not differ significantly between water-secure and water-insecure households (Table 1).

**Fig 1.**
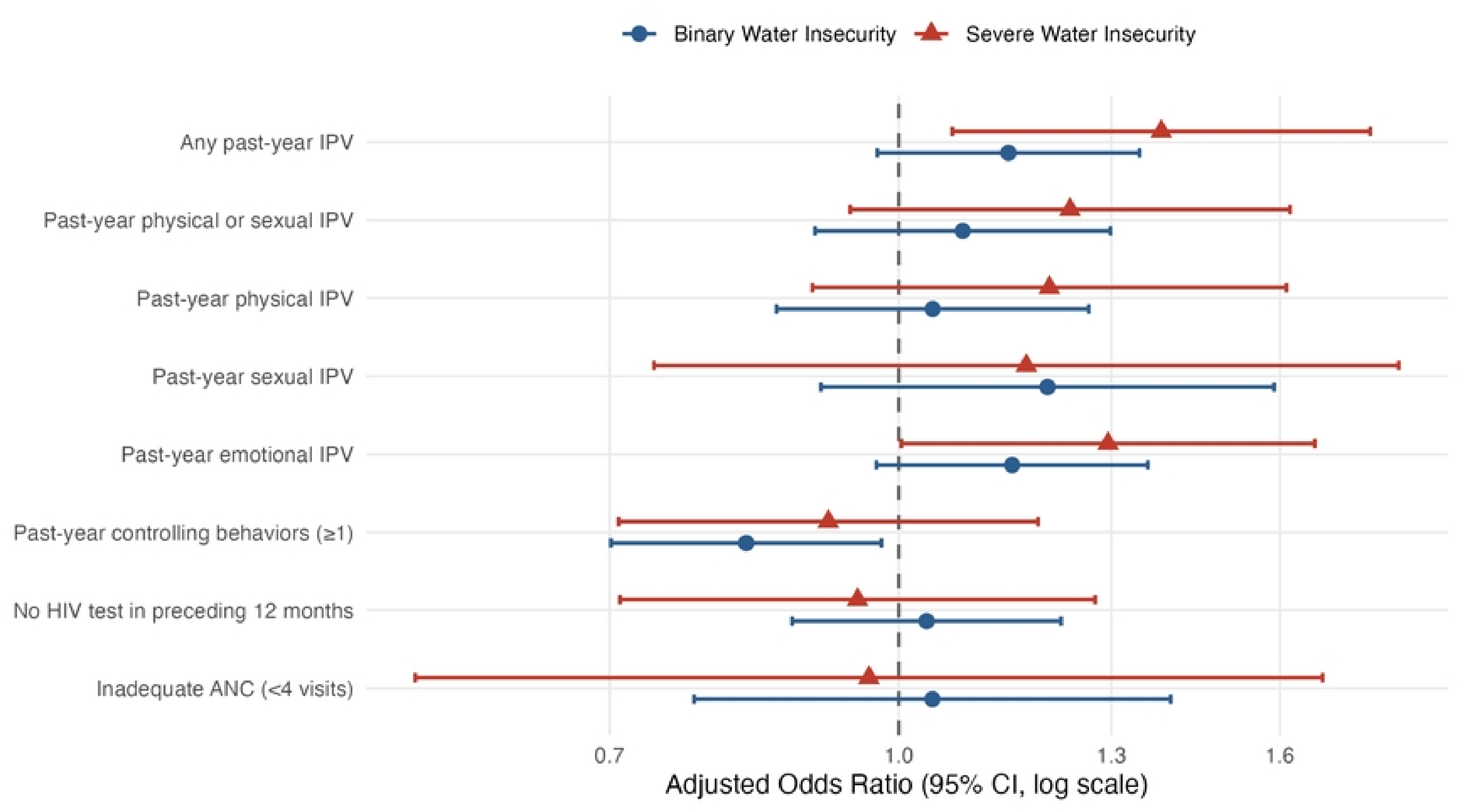
Adjusted Associations Between Household Water Insecurity, Intimate Partner Violence, and Care Engagement in the 2025 Rwanda Demographic and Health Survey. Points and horizontal bars represent survey-weighted adjusted odds ratios (aORs) and 95% confidence intervals (CIs) on a logarithmic scale. Blue circles represent binary household water insecurity (an unimproved drinking-water source or a round-trip water collection time exceeding 30 minutes), while red triangles represent severe household water insecurity (both an unimproved drinking-water source and a round-trip collection time exceeding 30 minutes). Water-secure households (an improved drinking-water source and a round-trip collection time of 30 minutes or less) served as the reference category. Estimates were derived from quasibinomial logistic regression models incorporating DHS domestic violence sampling weights (d005), primary sampling units (v021), and sampling strata (v023), and adjusted for age group, educational attainment, marital status, parity, non-water household asset score, urban or rural residence, and province. Sample sizes were N = 3,626 for all intimate partner violence and partner controlling behavior outcomes, n = 3,585 for past-year HIV testing, and n = 1,570 for inadequate antenatal care. Home or other-home delivery (n = 1,563; 20 unweighted events) was omitted from the forest plot because of wide confidence intervals and is reported in Table 3.

**Fig 2.**
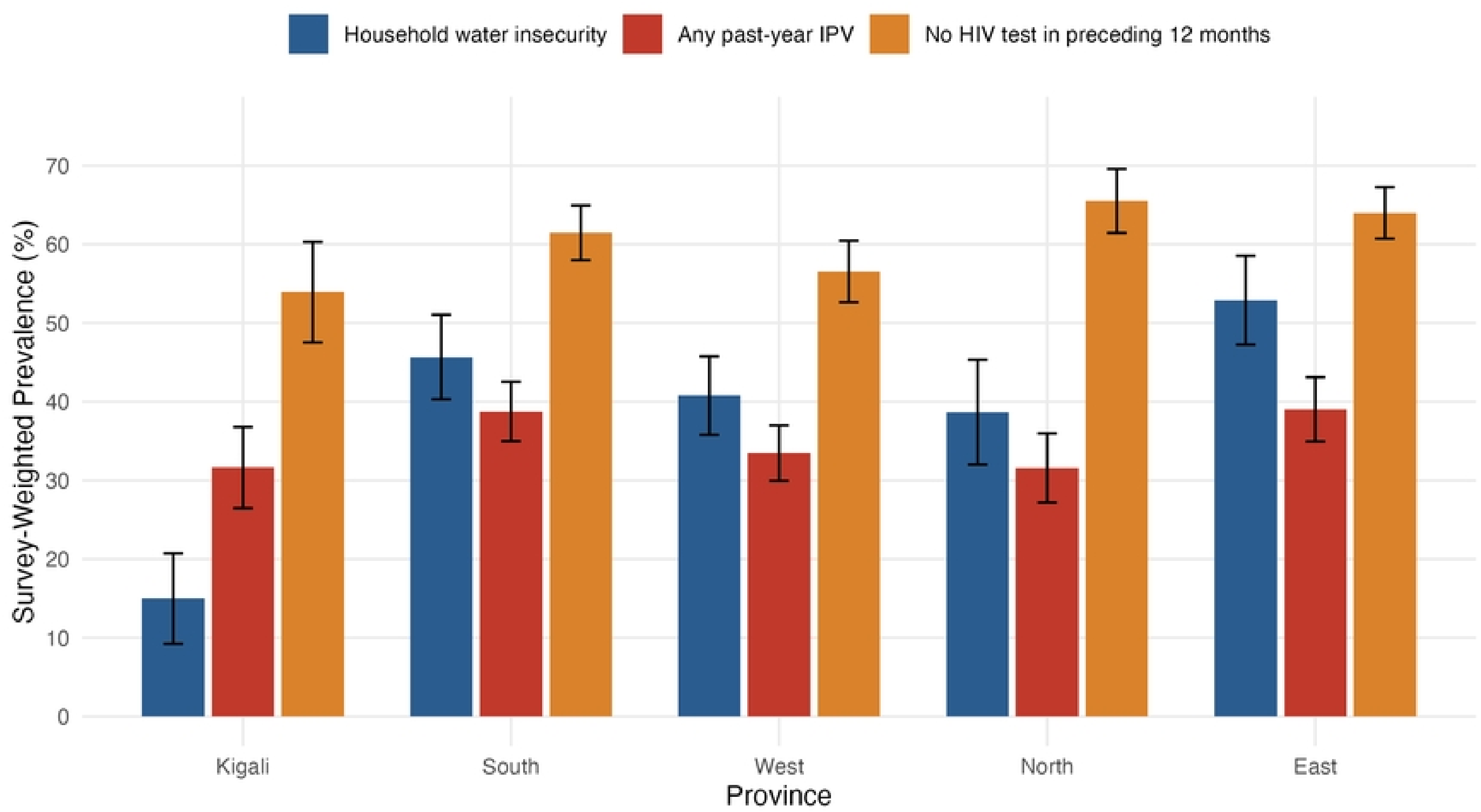
Subnational Distribution of Household Water Insecurity, Past-Year Intimate Partner Violence, and Missed Past-Year HIV Testing Across Rwanda’s Five Provinces, 2025. Bars show survey-weighted prevalence (%) and error bars show 95% confidence intervals among ever-partnered women aged 15–49 years (N = 3,626).

**Table 1.** Survey-weighted sociodemographic characteristics of ever-partnered women aged 15–49 years by household water insecurity status, 2025 Rwanda Demographic and Health Survey (N = 3,626).

| **Characteristic** | **Overall (%)** | **Water secure (%)** | **Water insecure (%)** | **p-value** |
|---|---|---|---|---|
| **Age group (years)** |  |  |  | **0.214** |
| 15–24 | 11.7 | 11.6 | 11.8 |  |
| 25–34 | 36.2 | 37.4 | 34.4 |  |
| 35–49 | 52.2 | 51.0 | 53.9 |  |
| **Educational attainment** |  |  |  | **<0.001** |
| No formal education | 8.9 | 8.5 | 9.4 |  |
| Primary | 63.0 | 57.5 | 70.8 |  |
| Secondary or higher | 28.1 | 34.0 | 19.8 |  |
| **Marital status** |  |  |  | **0.331** |
| Currently married/in union | 84.6 | 85.1 | 83.8 |  |
| Formerly married/in union | 15.4 | 14.9 | 16.2 |  |
| **Parity (live births)** |  |  |  | **<0.001** |
| 0 | 4.2 | 4.9 | 3.2 |  |
| 1–2 | 41.2 | 43.7 | 37.7 |  |
| 3 or more | 54.6 | 51.4 | 59.1 |  |
| **Non-water household asset score** |  |  |  | **<0.001** |
| Low (0 assets) | 37.4 | 27.9 | 50.9 |  |
| Middle (1 asset) | 29.1 | 26.2 | 33.1 |  |
| High (2 assets) | 33.5 | 45.9 | 16.1 |  |
| **Place of residence** |  |  |  | **<0.001** |
| Urban | 29.6 | 40.1 | 14.7 |  |
| Rural | 70.4 | 59.9 | 85.3 |  |
| **Province** |  |  |  | **<0.001** |
| Kigali | 13.8 | 20.0 | 5.0 |  |
| South | 21.6 | 20.0 | 23.8 |  |
| West | 21.0 | 21.2 | 20.6 |  |
| North | 14.7 | 15.5 | 13.7 |  |
| East | 28.9 | 23.3 | 36.9 |  |

***Notes:*** *Sample sizes are unweighted: overall N = 3,626; water-secure n = 2,127; water-insecure n = 1,499. Percentages are survey weighted using the DHS domestic violence sampling weight (d005). Water insecurity was defined as reliance on an unimproved drinking-water source or a round-trip water collection time exceeding 30 minutes. P-values are from design-adjusted Rao–Scott chi-square tests. Percentages may not sum to exactly 100% because of rounding.*

### Prevalence of Intimate Partner Violence and Healthcare Outcomes

Overall, 35.7% (95% CI: 33.8%–37.6%) of women reported at least one form of past-year IPV. The prevalence of past-year physical or sexual IPV was 23.3% (95% CI: 21.7%–25.0%), while 31.8% (95% CI: 30.1%–33.6%) reported emotional IPV. Lifetime physical, sexual, or emotional IPV was reported by 48.0% (95% CI: 46.0%–49.9%) of women. Past-year partner controlling behaviors were reported by 41.3% (95% CI: 39.5%–43.2%).

In bivariate comparisons, women in water-insecure households had a higher prevalence of any past-year IPV than women in water-secure households (40.4% vs. 32.4%; p < 0.001). Similar differences were observed for physical or sexual IPV (26.6% vs. 21.0%; p < 0.001), physical IPV (23.7% vs. 19.0%; p = 0.002), sexual IPV (10.4% vs. 7.4%; p = 0.005), emotional IPV (36.1% vs. 28.8%; p < 0.001), and lifetime IPV (53.7% vs. 44.0%; p < 0.001).

In contrast, past-year partner controlling behaviors did not differ significantly by household water insecurity status (40.5% vs. 42.0%; p = 0.430).

Among women with valid HIV-testing information, 60.7% (95% CI: 58.9%–62.5%) had not undergone HIV testing during the preceding 12 months. The prevalence was significantly higher among women in water-insecure households than among those in water-secure households (63.5% vs. 58.8%; p = 0.014). Inadequate ANC was reported by 22.2% of women with a recent live birth, with no significant difference by household water insecurity status (22.1% vs. 22.3%; p = 0.930). Home or other-home delivery was uncommon (1.2% overall) and did not differ significantly between water-insecure and water-secure households (1.4% vs. 1.1%; p = 0.615) (Table 2).

**Table 2.**
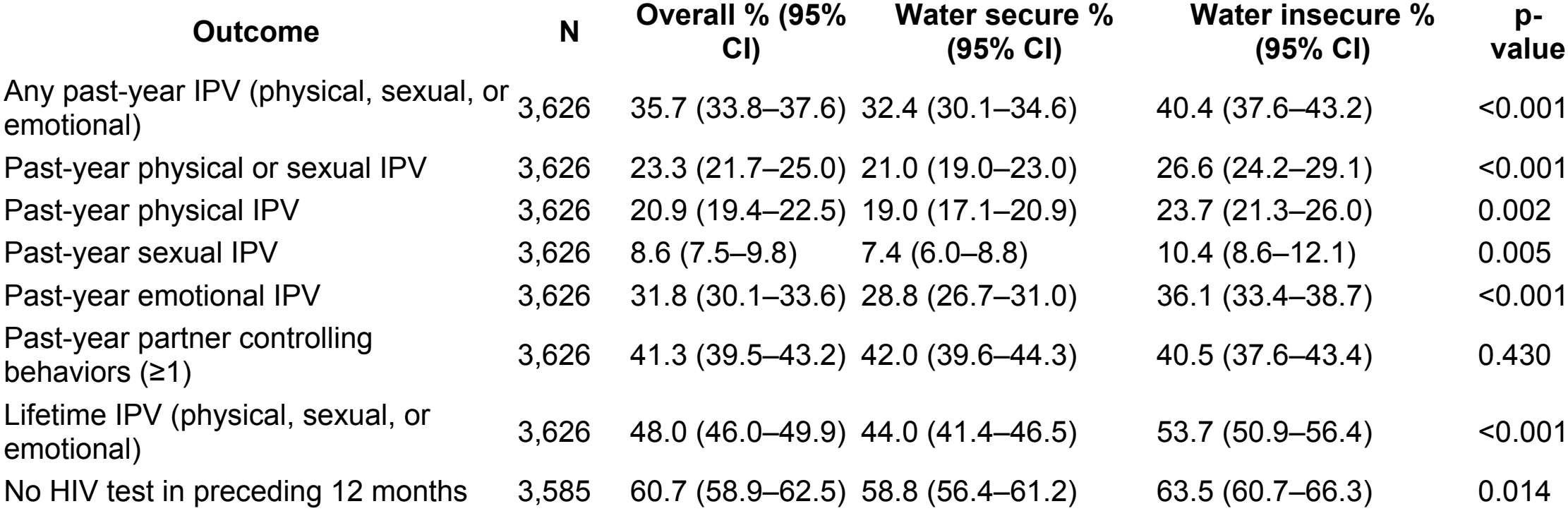
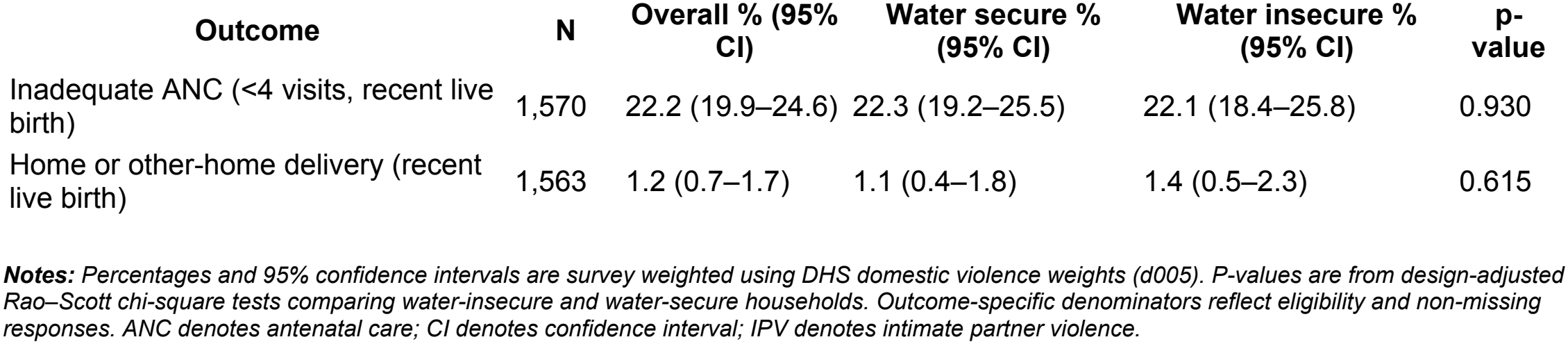
Survey-weighted prevalence of intimate partner violence, partner controlling behaviors, and healthcare utilization by household water insecurity status, 2025 Rwanda Demographic and Health Survey.

### Multivariable Associations Between Household Water Insecurity and Study Outcomes

In multivariable survey-weighted regression models, binary household water insecurity was not significantly associated with any past-year IPV (aOR = 1.14, 95% CI: 0.97–1.35; p = 0.101), past-year physical or sexual IPV (aOR = 1.08, 95% CI: 0.90–1.30; p = 0.395), or missed HIV testing during the preceding 12 months (aOR = 1.03, 95% CI: 0.88–1.22; p = 0.685).

Binary household water insecurity was associated with lower adjusted odds of past-year partner controlling behaviors (aOR = 0.83, 95% CI: 0.70–0.98; p = 0.027). No significant adjusted associations were observed for inadequate ANC or home or other-home delivery.

When household water insecurity was examined by severity, severe insecurity was associated with higher adjusted odds of any past-year IPV compared with water-secure households (aOR = 1.38, 95% CI: 1.07–1.79; p = 0.014). Severe insecurity was also associated with higher adjusted odds of lifetime IPV (aOR = 1.42, 95% CI: 1.07–1.88; p = 0.015). A weaker, borderline association was observed for past-year emotional IPV (aOR = 1.29, 95% CI: 1.00–1.67; p = 0.047). Moderate water insecurity was not significantly associated with these IPV outcomes.

Neither moderate nor severe water insecurity was significantly associated with past-year physical or sexual IPV, individual physical or sexual IPV domains, missed HIV testing, inadequate ANC, or home/non-facility delivery. Severe water insecurity was also not significantly associated with partner controlling behaviors (Table 3).

**Table 3.** Crude and adjusted associations between household water insecurity and intimate partner violence, partner controlling behaviors, and healthcare utilization, 2025 Rwanda Demographic and Health Survey.

| **Outcome** | **N** | **Crude OR (95% CI)** | **Binary aOR (95% CI)** | **Binary p-value** | **Moderate insecurity aOR (95% CI)** | **Moderate p-value** | **Severe insecurity aOR (95% CI)** | **Severe p-value** |
|---|---|---|---|---|---|---|---|---|
| Any past-year IPV | 3,626 | 1.41 (1.22–1.64) | 1.14 (0.97–1.35) | 0.101 | 1.08 (0.91–1.29) | 0.357 | 1.38 (1.07–1.79) | 0.014 |
| Past-year physical or sexual IPV | 3,626 | 1.37 (1.16–1.61) | 1.08 (0.90–1.30) | 0.395 | 1.04 (0.85–1.27) | 0.699 | 1.24 (0.94–1.62) | 0.127 |
| Past-year physical IPV | 3,626 | 1.32 (1.11–1.58) | 1.04 (0.86–1.26) | 0.670 | 1.00 (0.81–1.23) | 0.985 | 1.20 (0.90–1.61) | 0.212 |
| Past-year sexual IPV | 3,626 | 1.45 (1.12–1.88) | 1.20 (0.91–1.59) | 0.198 | 1.21 (0.90–1.62) | 0.203 | 1.17 (0.74–1.85) | 0.501 |
| Past-year emotional IPV | 3,626 | 1.39 (1.20–1.62) | 1.15 (0.97–1.36) | 0.101 | 1.11 (0.93–1.33) | 0.250 | 1.29 (1.00–1.67) | 0.047 |
| Past-year controlling behaviors (≥1) | 3,626 | 0.94 (0.81–1.09) | 0.83 (0.70–0.98) | 0.027 | 0.81 (0.67–0.96) | 0.017 | 0.92 (0.71–1.19) | 0.510 |
| Lifetime IPV | 3,626 | 1.48 (1.27–1.71) | 1.12 (0.95–1.32) | 0.175 | 1.05 (0.89–1.25) | 0.557 | 1.42 (1.07–1.88) | 0.015 |
| No HIV test in preceding 12 months | 3,585 | 1.22 (1.04–1.43) | 1.03 (0.88–1.22) | 0.685 | 1.06 (0.90–1.25) | 0.503 | 0.95 (0.71–1.27) | 0.733 |
| Inadequate ANC (<4 visits) | 1,570 | 0.99 (0.74–1.31) | 1.04 (0.78–1.40) | 0.782 | 1.06 (0.79–1.44) | 0.691 | 0.96 (0.55–1.69) | 0.897 |
| Home or other-home delivery | 1,563 | 1.27 (0.50–3.20) | 0.96 (0.36–2.53) | 0.927 | 1.18 (0.43–3.21) | 0.745 | 0.40 (0.05–2.95) | 0.368 |

***Notes:*** *Crude ORs are from survey-weighted univariable logistic regression models. Binary adjusted models compare any household water insecurity with water-secure households. Severity-graded adjusted models compare moderate and severe water insecurity separately with water-secure households as the common reference category. All adjusted models control for age group, educational attainment, marital status, parity, non-water household asset score, urban or rural residence, and province. Survey weights, primary sampling units, and sampling strata are incorporated into all models. OR denotes odds ratio; aOR denotes adjusted odds ratio; CI denotes confidence interval; ANC denotes antenatal care; IPV denotes intimate partner violence.*

### Sensitivity and Exploratory Subgroup Analyses

Sensitivity analyses demonstrated generally similar estimates when alternative socioeconomic adjustment and household water-source classifications were applied. Replacing the non-water household asset score with the full DHS wealth quintile yielded an adjusted OR of 1.10 (95% CI: 0.94–1.30; p = 0.241) for any past-year IPV. Reclassifying tanker-truck and cart-delivered water as improved sources produced a corresponding estimate of 1.15 (95% CI: 0.98–1.35; p = 0.095).

The inverse association between binary water insecurity and partner controlling behaviors was also observed under alternative model specifications, including adjustment for the full DHS wealth quintile (aOR = 0.80, 95% CI: 0.68–0.94; p = 0.008) and reclassification of tanker-truck and cart-delivered water as improved sources (aOR = 0.83, 95% CI: 0.70–0.98; p = 0.031).

In exploratory residential-stratified analyses, binary household water insecurity was associated with higher adjusted odds of any past-year IPV among urban women (aOR = 1.50, 95% CI: 1.03–2.19; p = 0.034), as well as past-year physical or sexual IPV (aOR = 1.68, 95% CI: 1.11–2.55; p = 0.015). Corresponding associations were not statistically significant among rural women.

The inverse association between household water insecurity and partner controlling behaviors was observed among rural women (aOR = 0.82, 95% CI: 0.68–1.00; p = 0.045), but not urban women (aOR = 0.79, 95% CI: 0.54–1.14; p = 0.202). No significant associations were observed between binary water insecurity and missed HIV testing or inadequate ANC in either residential subgroup (Table 4).

**Table 4.** Sensitivity Analyses and Exploratory Residential-Stratified Associations Between Household Water Insecurity and Selected Health Outcomes, 2025 Rwanda Demographic and Health Survey.

| **Outcome** | **Full DHS wealth quintile adjustment aOR (95% CI)** | **Tanker/cart sources reclassified as improved aOR (95% CI)** | **Rural subgroup aOR (95% CI)** | **Urban subgroup aOR (95% CI)** |
|---|---|---|---|---|
| Any past-year IPV | 1.10 (0.94–1.30), p = 0.241 | 1.15 (0.98–1.35), p = 0.095 | 1.06 (0.89–1.26), p = 0.531 | 1.50 (1.03–2.19), p = 0.034 |
| Past-year physical or sexual IPV | 1.03 (0.86–1.23), p = 0.749 | 1.08 (0.90–1.30), p = 0.385 | 0.97 (0.79–1.18), p = 0.762 | 1.68 (1.11–2.55), p = 0.015 |
| Past-year controlling behaviors | 0.80 (0.68–0.94), p = 0.008 | 0.83 (0.70–0.98), p = 0.031 | 0.82 (0.68–1.00), p = 0.045 | 0.79 (0.54–1.14), p = 0.202 |
| Lifetime IPV | 1.09 (0.92–1.30), p = 0.301 | 1.12 (0.95–1.32), p = 0.180 | 0.99 (0.82–1.20), p = 0.941 | 1.82 (1.29–2.56), p < 0.001 |
| No HIV test in preceding 12 months | 1.05 (0.89–1.24), p = 0.575 | 1.04 (0.88–1.23), p = 0.655 | 1.09 (0.90–1.31), p = 0.378 | 0.85 (0.59–1.23), p = 0.386 |
| Inadequate ANC (<4 visits) | 0.97 (0.72–1.30), p = 0.845 | 1.04 (0.77–1.39), p = 0.817 | 0.96 (0.68–1.34), p = 0.799 | 1.26 (0.71–2.26), p = 0.428 |
| Home or other-home delivery | 0.89 (0.35–2.24), p = 0.804 | 0.96 (0.36–2.54), p = 0.929 | 1.00 (0.29–3.38), p = 0.998 | 1.12 (0.19–6.61), p = 0.897 |

***Notes:*** *All estimates are adjusted odds ratios (aORs) with 95% confidence intervals (CIs). All models use binary household water insecurity as the exposure and adjust for age group, educational attainment, marital status, parity, the applicable household asset or wealth measure, and other specified covariates. The full DHS wealth quintile model replaces the non-water household asset score with the standard five-category DHS wealth index. The alternative source-classification model reclassifies tanker-truck and cart-delivered water as improved sources. Rural and urban subgroup analyses are exploratory and were conducted among 2,416 and 1,210 women, respectively. ANC subgroup analyses included 1,037 rural and 533 urban women. ANC denotes antenatal care; IPV denotes intimate partner violence. Home/non-facility delivery models were based on 20 unweighted home deliveries among 1,563 births (1,033 rural; 530 urban) and should be interpreted cautiously due to sparse events and wide confidence intervals.*

Among urban women, household water insecurity was also associated with higher adjusted odds of lifetime IPV (aOR = 1.82, 95% CI: 1.29–2.56; p < 0.001), whereas no association was observed among rural women (aOR = 0.99, 95% CI: 0.82–1.20; p = 0.941) (Table 4).

## Discussion

In this nationally representative analysis of 3,626 ever-partnered women aged 15–49 years in Rwanda, 41.5% lived in households experiencing water insecurity, defined operationally by reliance on an unimproved drinking-water source, round-trip water collection times exceeding 30 minutes, or both. Women in water-insecure households had higher unadjusted prevalences of past-year physical, sexual, and emotional intimate partner violence (IPV), as well as missed HIV testing during the preceding 12 months. However, these associations were generally attenuated after adjustment for sociodemographic and geographic characteristics. Four principal findings emerged: severe rather than binary household water insecurity was independently associated with several IPV outcomes; exploratory urban-stratified analyses identified associations with both recent and lifetime IPV; maternal healthcare utilization did not differ significantly by household water insecurity; and an inverse association was observed between water insecurity and partner controlling behaviors.

First, the severity of household water insecurity appeared more informative than its binary presence when examining associations with IPV. Although binary water insecurity was not significantly associated with any past-year IPV after covariate adjustment, severe water insecurity, characterized by the simultaneous presence of an unimproved drinking-water source and round-trip collection times exceeding 30 minutes, was associated with 38% higher adjusted odds of any past-year IPV and 42% higher adjusted odds of lifetime IPV. Severe water insecurity was also associated with higher adjusted odds of past-year emotional IPV, although this association was borderline statistically significant (aOR = 1.29, 95% CI: 1.00–1.67; p = 0.047). These findings suggest that the accumulation of multiple household water-access disadvantages may be more consequential than either deficit considered independently. They are consistent with previous qualitative and quantitative research documenting relationships between inadequate water access, time poverty, psychosocial distress, and gender-based violence [3–7]. Limited and unreliable water access may increase household stress through competing domestic responsibilities, resource constraints, and conflict over water collection. However, these potential pathways were not directly measured in the present study and warrant investigation in longitudinal and mixed-methods research.

Second, exploratory residential-stratified analyses identified important associations between household water insecurity and IPV among urban women. Binary water insecurity was associated with higher adjusted odds of past-year physical or sexual IPV (aOR = 1.68, 95% CI: 1.11–2.55; p = 0.015) and any past-year IPV (aOR = 1.50, 95% CI: 1.03–2.19; p = 0.034). Notably, urban-stratified analyses also identified an association with lifetime IPV (aOR = 1.82, 95% CI: 1.29–2.56; p < 0.001). Corresponding associations were not statistically significant among rural women. These findings raise the possibility that the relationship between household water insecurity and IPV varies across residential contexts. In urban and peri-urban settings, limited access to nearby improved water sources may create particular financial and logistical pressures, especially where households must purchase water or depend on distant collection points. Conversely, off-premises water collection may be more commonplace in rural settings, potentially resulting in different social and household contexts surrounding water access [4,6,18]. These explanations remain hypotheses, as the study did not directly assess water-purchasing expenditures, perceived relative deprivation, or household conflict related to water collection. Furthermore, because the urban and rural estimates were obtained from separate exploratory models, differences in statistical significance should not be interpreted as evidence of statistically significant effect modification without a formal interaction analysis. The urban findings, particularly those concerning lifetime IPV, should therefore be interpreted cautiously and investigated in future studies.

Third, household water insecurity was not significantly associated with antenatal care (ANC) utilization or home/non-facility delivery. The prevalence of inadequate ANC was nearly identical among women in water-secure and water-insecure households (22.3% and 22.1%, respectively), while home or other-home delivery remained uncommon in both groups (1.1% and 1.4%, respectively). Adjusted analyses similarly showed no statistically significant associations between binary water insecurity and either outcome. Facility-based delivery exceeded 98% across both household water-access categories. These findings suggest that routine maternal healthcare utilization remained high despite substantial household water-access disparities. Rwanda’s decentralized primary healthcare infrastructure, community health worker networks, and broad coverage of community-based health insurance may contribute to maintaining access to essential maternal health services [12,13]. Nevertheless, the cross-sectional design does not permit attribution of these utilization patterns to specific health-system mechanisms or establish that the healthcare system causally buffers the consequences of household water insecurity. Moreover, our ANC analysis used the conventional four-visit threshold for comparability with DHS indicators, rather than the more recent WHO recommendation of eight or more antenatal contacts.

For HIV service engagement, women in water-insecure households had a higher unadjusted prevalence of missed HIV testing during the preceding 12 months than women in water-secure households (63.5% versus 58.8%). However, this association was attenuated after adjustment and was no longer statistically significant. This pattern suggests that differences in HIV testing may partly reflect underlying socioeconomic and geographic inequalities associated with household water access rather than an independent relationship with water insecurity. Previous research has documented associations between water insecurity and adverse HIV-related outcomes, including reduced treatment engagement and viral suppression [11]. However, the present analysis evaluated self-reported HIV testing recency rather than HIV status, antiretroviral treatment engagement, or viral suppression. Accordingly, these findings should not be interpreted as evidence that household water insecurity directly affects HIV treatment outcomes.

An additional and unexpected finding was the inverse association between binary household water insecurity and past-year partner controlling behaviors after covariate adjustment (aOR = 0.83, 95% CI: 0.70–0.98; p = 0.027). This association appeared to be driven by moderate water insecurity in the severity-graded model (aOR = 0.81, 95% CI: 0.67–0.96; p = 0.017), whereas severe water insecurity was not significantly associated with controlling behaviors. This finding contrasts with the positive associations observed for physical, sexual, and emotional IPV in the severe water-insecurity and urban-stratified models. Controlling behaviors represent a conceptually distinct dimension of partner dynamics, reflecting surveillance, jealousy, and restrictions on women’s social interactions and mobility rather than necessarily involving physical or emotional aggression. One possible explanation is that partner surveillance and jealousy behaviors follow different socioeconomic, residential, or household labor norms than acute physical or emotional violence—for instance, where women routinely travel outside the home to collect water, or where household roles differ across residential settings. These explanations remain speculative because the study did not directly examine the motivations, circumstances, or relationship dynamics underlying controlling behaviors, and unmeasured household or reporting factors may also contribute to the observed association. Importantly, this finding should not be interpreted as evidence that water insecurity protects against coercive or controlling relationships; rather, it underscores the importance of examining distinct dimensions of IPV separately rather than assuming that all forms of partner violence share identical social and structural determinants. Further research is needed to clarify these relationships.

Taken together, these findings highlight the importance of considering household water insecurity as a multidimensional structural condition rather than a simple binary indicator of access. The persistence of associations between severe water insecurity and IPV after adjustment suggests that compounded water-access disadvantages may identify households experiencing particularly substantial structural vulnerability. The urban-stratified findings, including the association with lifetime IPV, further suggest that residential context may be relevant when examining the relationship between water insecurity and women’s safety. At the same time, the inverse association with controlling behaviors demonstrates that different dimensions of IPV may have distinct relationships with household water access. Gender-responsive water infrastructure planning, improved access to reliable and conveniently located drinking water, and integration of IPV screening, referral, and support services into community health systems represent complementary public health priorities. Such efforts should recognize that improvements in water access alone are unlikely to address the multiple interpersonal and structural determinants of violence. Intervention studies are needed to establish whether improving household water access reduces IPV or improves healthcare engagement and to identify the contexts in which these interventions may be most effective.

### Strengths and Limitations

This study has several strengths. First, it used newly collected, nationally representative data from the 2025 Rwanda Demographic and Health Survey, providing contemporary national evidence on household water insecurity and women’s health. Second, restricting the primary analysis to ever-partnered women and applying the official DHS domestic violence subsample weights supported an appropriately defined analysis of intimate partner violence while accounting for the domestic violence module’s sampling design. Third, examining both binary and severity-graded household water insecurity allowed us to distinguish associations involving individual water-access deficits from those involving compounded disadvantages. Fourth, the study evaluated multiple dimensions of IPV, including physical, sexual, emotional, and controlling behaviors, alongside maternal and HIV service utilization. Fifth, adjustment for a non-water household asset score rather than the standard DHS wealth index reduced potential mathematical coupling between the exposure and a composite socioeconomic measure incorporating drinking-water characteristics. Finally, sensitivity analyses using alternative household water-source classifications and socioeconomic adjustment, together with exploratory residential-stratified analyses, provided additional context for interpreting the primary findings.

Several limitations should also be considered. First, the cross-sectional design precludes establishing temporality or causal relationships between household water insecurity and IPV or healthcare utilization. Although IPV outcomes captured experiences during the preceding 12 months, household water source and collection time were measured at the time of the survey. Consequently, the measured household water conditions may not fully represent exposure throughout the IPV recall period, and changes in household water access over time could have resulted in exposure misclassification.

Second, household water insecurity was operationalized using drinking-water source classification and collection time rather than a validated experiential measure such as the Household Water InSecurity Experiences (HWISE) Scale [2]. These indicators capture important dimensions of physical access but do not fully characterize water reliability, seasonal availability, affordability, perceived water quality, interruptions in supply, or intra-household water allocation. Accordingly, our operational definition should not be interpreted as a comprehensive measure of experiential household water insecurity.

Third, the classification of water sources required operational decisions concerning delivered water sources, including tanker trucks and carts. Although alternative source classifications were examined in sensitivity analyses, differences between water-service classification frameworks may affect comparability with other studies. The three-category severity measure was constructed for this analysis and should not be interpreted as a previously validated water insecurity scale.

Fourth, IPV is sensitive and potentially underreported because of stigma, fear of partner retaliation, and social desirability bias. Although the DHS domestic violence module incorporates established privacy and respondent-safety procedures, underreporting may have affected prevalence estimates and observed associations. Additionally, the analysis was restricted to ever-partnered women selected for the domestic violence module, limiting generalizability to never-partnered women and other populations.

Fifth, HIV testing recency was self-reported and may be subject to recall or reporting error. The analysis did not evaluate laboratory-confirmed HIV status, antiretroviral treatment engagement, or viral suppression. Similarly, maternal healthcare outcomes were restricted to women with a recent live birth and therefore do not capture all pregnancy-related healthcare experiences. The use of fewer than four ANC visits as the primary inadequate-care threshold was retained for comparability with conventional DHS indicators but does not fully reflect current WHO recommendations for eight or more antenatal contacts.

Sixth, residual confounding remains possible despite adjustment for age, education, marital status, parity, household assets, residence, and province. In addition, the two-item non-water household asset score (electricity and improved flooring) is a limited proxy for household socioeconomic position. Other potentially relevant factors, including household income, employment, partner characteristics, relationship duration, household composition, and local water infrastructure, were not fully captured in the analytical models. The observed associations therefore should not be interpreted as independent of all socioeconomic, interpersonal, and contextual influences.

Seventh, some outcomes, particularly home/non-facility delivery, were uncommon, resulting in imprecise estimates and wide confidence intervals. The absence of statistically significant associations for these outcomes should therefore not be interpreted as definitive evidence of no relationship. Finally, multiple IPV outcomes, water insecurity specifications, sensitivity analyses, and exploratory residential subgroups were examined. Some statistically significant findings, particularly those with p-values close to 0.05, may reflect chance findings arising from multiple comparisons. The urban-stratified analyses were exploratory and should be interpreted cautiously pending confirmation in independent studies and formal interaction testing.

## Conclusion

More than two-fifths of ever-partnered women in Rwanda experienced household water insecurity in 2025. Although binary household water insecurity was not independently associated with most IPV or healthcare-utilization outcomes after adjustment, severe household water insecurity remained associated with higher adjusted odds of past-year and lifetime IPV. Exploratory residential-stratified analyses further identified associations between household water insecurity and recent IPV among urban women. In contrast, ANC utilization and facility-based delivery did not differ significantly by binary household water insecurity status.

These findings suggest that the severity and residential context of household water insecurity may be important considerations when examining its relationship with women’s experiences of violence. Integrating gender-responsive water infrastructure investments with accessible, community-based IPV screening, prevention, and support services may help address intersecting structural vulnerabilities and advance water security, gender equity, and women’s health in Rwanda.

## Supporting Information

S2 File. Reproducible R statistical analysis script. S2 Checklist. STROBE Statement: checklist of items that should be included in reports of cross-sectional studies.

## Declaration of Generative AI and AI-assisted Technologies in the Writing Process

During the preparation of this manuscript, the author used Google Gemini (https://gemini.google.com) to assist with language editing, copyediting, streamlining prose, and troubleshooting R statistical analysis code. After using this tool, the author independently executed and verified all code, audited all cited references against primary sources, edited the content as needed, and takes full responsibility for the integrity and accuracy of the publication.

## Author Contributions

Conceptualization: VW. Data curation: VW. Formal analysis: VW. Methodology: VW. Visualization: VW. Writing – original draft: VW. Writing – review & editing: VW.

## Data Availability Statement

All data files are available from the Demographic and Health Surveys (DHS) Program repository (https://dhsprogram.com/) upon registration and approval for the 2025 Rwanda Demographic and Health Survey (RWIR91FL.DTA and RWHR91FL.DTA). Because these third-party datasets contain sensitive health and biomarker records, access requires free user registration and authorization from The DHS Program; the authors had no special access privileges that others would not have. All R scripts used to reproduce the analyses are provided in Supporting Information (S2 File).

